# Shared Microangiopathy and Distinct Autophagy-Associated Myofiber Pathology in Anti-SMN Complex, Anti-RuvBL1/2 and Anti-Ku Scleromyositis

**DOI:** 10.64898/2026.12.21.26371154

**Authors:** Benjamin Ellezam, Yves Troyanov, Margherita Giannini, Alain Meyer, Béatrice Soucy, Alexandra Baril-Dionne, Alessandra Bruns, Catherine Champagne, Isabelle Deschênes, Sophie Ligier, Bianca Lovisi, Jason Karamchandani, Erin K. O’Ferrall, Minoru Satoh, Marvin J. Fritzler, Marie Hudson, Valérie Leclair, Océane Landon-Cardinal

**Author notes:** **Corresponding author:** Benjamin Ellezam, MD, PhD Division of Pathology, CHU Ste-Justine, 3175 chemin de la Côte-Ste-Catherine Montréal (Québec) H3T 1C5 Canada.

## Abstract

Scleromyositis is characterized in large part by its distinctive capillary pathology with prominent basement membrane reduplication, but the extent to which autoantibody specificities define different patterns of muscle injury remains unclear, particularly for anti-SMN complex and anti-RuvBL1/2, which are absent from conventional immunoassay panels. We compared histopathological and ultrastructural findings in muscle biopsies from 22 patients with scleromyositis (anti-SMN, n=9; anti-RuvBL1/2, n=6; anti-Ku, n=7) and 9 anti-HMGCR immune-mediated necrotizing myopathy (IMNM) controls. Despite comparable necrosis/regeneration scores, all three scleromyositis subsets showed distinctive light microscopic and ultrastructural capillary pathology not observed in IMNM. Perifascicular sarcolemmal MHC-I (12/22 vs 0/9, p<0.01) and focal MHC-II expression (10/22 vs 0/9, p=0.03) were significantly more frequent in scleromyositis. Biopsies from anti-SMN–positive and anti-Ku–positive patients showed coarse p62/LC3-positive aggregates (8/9 and 7/7, respectively), sometimes with complex autophagic vacuoles enclosing myofibrillar material. In contrast, those from anti-RuvBL1/2–positive patients lacked these aggregates (0/6, p<0.01) and showed less inflammatory pathology, often exhibiting a minimal myositis with capillary pathology pattern. Endomysial fibrosis was absent or mild in 20/22 scleromyositis biopsies despite prominent microangiopathy. This study broadens the recognized seropathological spectrum of scleromyositis and provides diagnostic clues suggesting anti-SMN or anti-RuvBL1/2 autoantibodies when initial immunoassay panels are negative.

## 1. Introduction

Systemic sclerosis (SSc) is a systemic autoimmune disease characterized by vasculopathy, immune dysregulation and fibrosis. Muscle involvement is increasingly recognized as an organ manifestation of SSc, referred to as scleromyositis, rather than an overlap with another autoimmune myositis (AIM) subset [1–4]. Scleromyositis encompasses a broad clinical spectrum, including patients presenting with predominant muscle disease and only subtle SSc features, often without skin thickening (*sine scleroderma*). Consequently, many patients fail to fulfill current classification criteria for either SSc [5] or AIM [6], emphasizing the importance of integrating clinical, serological, capillaroscopic and histopathological findings.

Muscle biopsies in scleromyositis show considerable histopathological heterogeneity, ranging from minimal myositis with capillary pathology (MMCP) to inflammatory, immune-mediated necrotizing myopathy (IMNM)-like and fibrosing patterns [2]. Despite this heterogeneity, prominent capillary basement membrane (BM) reduplication has been identified as a unifying histopathological feature, distinguishing scleromyositis from other AIM subsets [7,8]. And in biopsies with an IMNM-like pattern, less prominent capillary abnormalities may still suggest scleromyositis, particularly when accompanied by perifascicular sarcolemmal major histocompatibility complex class I (MHC-I) or MHC-II expression [8]. More recently, serologically associated histopathological features have been described in anti-Ku scleromyositis, which may exhibit conspicuous sarcoplasmic protein aggregates and autophagy-associated abnormalities [9,10].

The serological spectrum of scleromyositis includes well-recognized SSc-overlap autoantibodies such as anti-PM/Scl, anti-U1-RNP and anti-Ku, as well as more recently identified anti-RuvBL1/2 and anti-survival of motor neuron complex (anti-SMN) antibodies. Anti-RuvBL1/2 was initially associated with diffuse cutaneous SSc and frequent skeletal muscle involvement [11], whereas anti-SMN was associated with prominent muscle involvement, calcinosis, and a characteristic nuclear-dot antinuclear antibody (ANA) pattern (AC-6,7) [12] sometimes obscured by other ANA such as anti-U1-RNP [13]. Notably, anti-SMN was detected in 39/66 (59%) patients with anti-U1-RNP-positive mixed connective tissue disease (MCTD) and was associated with a more severe SSc-related phenotype [13]. Severe necrotizing myopathy has also been reported in a patient with both anti-SMN and anti-U1-RNP antibodies [14].

Neither anti-SMN nor anti-RuvBL1/2 is included in commercial immunoassay panels, making recognition of suggestive clinicopathological features essential to prompt specialized serological testing. This is particularly relevant in patients with suspected IMNM but negative anti-signal recognition particle (SRP) and anti-3-hydroxy-3-methylglutaryl-CoA reductase (HMGCR) serology, often classified as having “seronegative” IMNM. Indeed, a previous series of seronegative IMNM reported frequent extramuscular manifestations and associated connective tissue diseases, yet neither anti-SMN nor anti-RuvBL1/2 was tested, raising the possibility of unrecognized scleromyositis [15]. The muscle pathology associated with these autoantibodies remains poorly characterized. While only a few muscle biopsies from anti-RuvBL1/2-positive patients have been described in detail [16,17], the systematic histopathological and ultrastructural features of anti-SMN scleromyositis have not been reported.

Herein, we provide a comparative histopathological and ultrastructural characterization of anti-SMN, anti-RuvBL1/2 and anti-Ku scleromyositis, using anti-HMGCR IMNM as a comparator. The three scleromyositis subsets showed similar microvascular abnormalities despite substantial differences in immune and autophagy-associated myofiber pathology.

## 2. Methods

### 2.1. Patient cohorts and clinical data

This retrospective study included all patients with anti-SMN (n=9), anti-RuvBL1/2 (n=6) or anti-Ku (n=7) antibodies for whom archival muscle biopsy material was available, identified through the CHU Sainte-Justine and Montreal Neurological Institute pathology archives from the Canadian Inflammatory Myopathy Study (CIMS) registry. In our network, testing for anti-SMN and anti-RuvBL1/2 was generally pursued in patients with clinical findings and/or ANA patterns suggestive of these autoantibodies when conventional commercial immunoassay panels were negative. Nine anti-HMGCR IMNM patients were selected as controls based on the availability of the complete histopathological staining panel.

ANA were detected by indirect immunofluorescence on HEp-2 substrates (Werfen, San Diego, CA) at a screening serum dilution of 1:80, and where possible, the resulting HEp-2 immunofluorescence (IF) patterns were classified according to the International Consensus on ANA Patterns (ICAP) [18]. All patients underwent testing with a line blot (Euroimmun, Lübeck, Germany) and an extractable nuclear antigen (ENA) panel. Anti-Ku antibodies were detected either by line blot (6/7) or immunoprecipitation (IP) (1/7). All seven patients had a concordant AC-4,5 nuclear speckled ANA pattern [2]. Anti-RuvBL1/2 antibodies were detected by IP, while anti-SMN antibodies were detected by IP (8/9) or addressable laser bead immunoassay (ALBIA) (1/9) using recombinant full-length human SMN1 and gemin3 proteins as previously published [13,14,19]. Anti-TRIM21/Ro52 antibodies were detected by line blot (Euroimmun). Anti-HMGCR antibodies were detected by enzyme-linked immunosorbent assay (ELISA; Inova/Werfen, San Diego, CA).

Cumulative clinical, serological and laboratory data were retrospectively obtained from CHU Sainte-Justine pathology records and the CIMS registry. Individual SSc-associated features reported by treating physicians were collected and grouped into three categories: American College of Rheumatology/European Alliance of Associations for Rheumatology (ACR/EULAR) SSc features, additional non-ACR/EULAR SSc features, and myologic SSc features, as proposed by Landon-Cardinal et al. [2].

All additional staining not previously performed for diagnostic purposes was carried out at CHU Sainte-Justine on archived specimens, with informed consent obtained through the Neuromax biobank or CIMS registry.

### 2.2. Light microscopy, histochemistry and immunohistochemistry

Histopathological analysis was performed on frozen sections of open muscle biopsies using hematoxylin-eosin-saffron (HES), modified Gomori trichrome, NADH-tetrazolium reductase (NADH-TR), combined cytochrome c oxidase–succinate dehydrogenase (COX-SDH), acid phosphatase (AcP), MHC-I (clone W6/32, 1:100), MHC-II (clone TAL-IB5, 1:200), C5b-9 (clone aE11, 1:100), collagen IV (Col4; clone CIV22, 1:20), myxovirus resistance protein A (MxA; clone M143, 1:200), p62 (ab56416, 1:4000), and microtubule-associated protein 1 light chain 3 (LC3; clone G-2, sc-271625, 1:2000). Immunohistochemistry, including Col4 IF, was performed using a Dako Link 48 autostainer (Agilent, Santa Clara, CA).

All available slides were reviewed by a single neuropathologist (BE), without blinding to the serological diagnosis. Necrosis/regeneration and endomysial fibrosis were evaluated using a semiquantitative scoring system, as previously described [8]. Necrosis/regeneration was scored as absent (0), rare isolated (1), multiple scattered (2), or confluent necrotic/regenerative fibers (3). Endomysial fibrosis was graded as absent (0), thin collagen deposits along the endomysium (1), thicker collagen deposits focally encircling atrophic fibers (2), or widespread dystrophic changes with prominent collagen deposition (3). Overall histopathological severity on HES-stained sections was assessed using a visual analog scale (VAS) ranging from 0 (no abnormality) to 10 (most severe abnormalities).

### 2.3. Capillary immunofluorescence and ultrastructural analysis

On Col4 IF, the term *enlarged capillary profiles* was preferred over *capillary enlargement*, as the same “enlarged” appearance may reflect extensive BM reduplication surrounding atrophic endothelial cells, endothelial swelling, or luminal dilation. Capillary dropout was considered present when the number of myofibers within a fascicle exceeded the number of capillaries, and enlarged capillary profiles when many capillaries had a Col4-outlined diameter approximately twice that of normal controls.

Electron microscopy was performed on transverse sections of resin-embedded muscle specimens as previously described [8]. Capillary BM reduplication was assessed by counting distinct concentric BM layers covering >75% of the capillary circumference. The proportion of capillaries showing ≥4 BM layers and the maximum number of BM layers per capillary were recorded for each biopsy. Prominent BM reduplication was defined as ≥4 layers in >50% of a minimum of 20 examined capillaries. Additional ultrastructural observations included endothelial changes, diffuse BM thickening, pericyte process ensheathment, myofibrillar alterations and autophagic vacuoles.

### 2.4. Statistical analysis

Descriptive statistics were used to summarize histopathological findings. Categorical variables were reported as numbers and proportions, and quantitative variables as means or medians with ranges, as appropriate. Two principal comparisons were performed: (1) among the three scleromyositis serological subgroups and (2) between all scleromyositis cases combined (n=22) and anti-HMGCR IMNM controls (n=9).

The two-sided Fisher–Freeman–Halton exact test was used for categorical comparisons among the three scleromyositis subgroups, and Fisher’s exact test for two-group categorical comparisons. The Kruskal–Wallis test was used for quantitative comparisons among three groups and the Mann–Whitney U test for comparisons between two groups. Additional exploratory analyses compared anti-SMN single-positive and anti-SMN/U1-RNP double-positive cases, and sensitivity analyses were performed after exclusion of the double-positive cases.

All tests were two-sided, with statistical significance set at *p* < 0.05. P-values below 0.01 were reported as p < 0.01. No adjustment for multiple comparisons was performed given the exploratory nature of the analyses. Nonsignificant results were reported as *p* = ns. Cases with missing or unevaluable observations were excluded from the corresponding variable-specific comparisons.

### 2.5. Ethics statement

The study was approved by the CHU Ste-Justine Ethics Committee (MP-0502020-2146).

## 3. Results

### 3.1. Features of the scleromyositis cohort stratified by serological subset

The scleromyositis cohort comprised 22 patients from three serological subsets: anti-SMN (n=9), anti-RuvBL1/2 (n=6) and anti-Ku (n=7). In the anti-SMN group, 3 of 9 also had anti-U1-RNP. Clinical and laboratory features are presented in Table 1 and reflect cumulative longitudinal observations, with follow-up extending up to 20 years. Detailed SSc features are presented in Supplementary Table 1. Proximal muscle weakness (86%) and elevated creatine kinase (CK) (100%) were common across all three subsets, while Raynaud phenomenon was frequent (68%) and digital ulcers were observed in four patients (18%). Anti-SMN patients had the highest frequency of distal weakness (67%) and the lowest frequency of myocarditis (11%). Anti-RuvBL1/2 patients frequently presented with Raynaud phenomenon (83%), diffuse scleroderma (50%), myocarditis (67%) and interstitial lung disease (50%). Anti-Ku patients were older (mean age 67 years, compared to 59 years in both other groups) and were the only subset with an SSc-overlap antibody included in routine commercial line-blot panels.

**Table 1.** Clinical and laboratory features.

|  | **Anti-SMN<br>n=9** | **Anti-RuvBL1/2<br>n=6** | **Anti-Ku<br>n=7** | *p* values<sup>1</sup> |
|---|---|---|---|---|
| **Demographics** |  |  |  |  |
| Mean age at muscle biopsy, years (range) | 59 (46-77) | 59 (34-72) | 67 (52-75) | ns |
| Female sex, n (%) | 8 (89) | 4 (67) | 6 (86) | ns |
| **Muscle features** |  |  |  |  |
| Muscle weakness, n (%) | 9 (100) | 4 (67) | 6 (86) | ns |
| Proximal weakness | 9 (100) | 4 (67) | 6 (86) | ns |
| Distal weakness, n (%) | 6 (67) | 2 (33) | 1 (14) | ns |
| Head drop, n (%) | 2 (22) | 1 (17) | 1 (14) | ns |
| Dysphagia, n (%) | 4 (44) | 1 (17) | 3 (43) | ns |
| Myopathic EMG, n (%) | 8/8 (100) | 6 (100) | 6/6 (100) | ns |
| **SSc features** |  |  |  |  |
| Raynaud phenomenon, n (%) | 6 (67) | 5 (83) | 4 (57) | ns |
| Digital ulcers | 2 (22) | 2 (33) | 0 (0) | ns |
| Diffuse scleroderma | 1 (11) | 3 (50) | 0 (0) | ns |
| Limited scleroderma | 2 (22) | 0 (0) | 2 (29) | ns |
| Sine scleroderma | 6 (67) | 3 (50) | 5 (71) | ns |
| Myocarditis | 1 (11) | 4 (67) | 4 (57) | ns |
| ILD | 2 (22) | 3 (50) | 4 (57) | ns |
| Abnormal NVC | 5/8 (63) | 4/5 (80) | 4/7 (57) | ns |
| **Laboratory features** |  |  |  |  |
| Elevated CK, n (%) | 9 (100) | 6 (100) | 7 (100) | ns |
| Peak serum CK level, IU/L, median (range) | 2,493 (357-6,000) | 2,557 (1,883-3,900) | 2,649 (966-4,400) | ns |
| Positive HEp-2 IF, n (%) | 9 (100) | 6 (100) | 7 (100) | ns |
| ANA ≥ 1/640, n (%) | 9 (100) | 4 (67) | 7 (100) | ns |
| Positive cytoplasmic staining, n (%) | 5 (56) | 5 (83) | 1 (14) | ns |
| No SSc autoantibody fine specificity on line blot, n (%) | 6 (67) | 6 (100) | 0/6 (0) | **<0.01** |
| Classic SSc-specific autoantibodies, n (%) | 0 (0) | 0 (0) | 0 (0) | ns |
| SSc-overlap autoantibodies, n (%) | 3<sup>2</sup> (33) | 0 (0) | 7 (100) | **<0.01** |
| Positive anti-TRIM21/Ro52, n (%) | 6 (67) | 6 (100) | 0 (0) | **<0.01** |

*p*-values<sup>1</sup> represent comparisons among the three scleromyositis subgroups using the two-sided Fisher–Freeman–Halton exact test for categorical variables and the Kruskal–Wallis test for quantitative variables. <sup>2</sup>These 3 anti-SMN patients were also positive for anti-U1-RNP. ANA, antinuclear antibodies; CK, creatine kinase; EMG, electromyography; IF, immunofluorescence, ILD, interstitial lung disease; NVC, nailfold videocapillaroscopy; ns, not significant; SSc, systemic sclerosis.

### 3.2. HEp-2 immunofluorescence patterns across scleromyositis subsets

On HEp-2 immunofluorescence, 21/22 (95%) patients had a nuclear immunofluorescence staining pattern, including 10 with concomitant cytoplasmic staining, while one anti-RuvBL1/2 patient exhibited cytoplasmic staining alone (AC-19,20). A nuclear-dot pattern (AC-6,7) was observed in all six anti-SMN single-positive patients, whereas the three anti-SMN/U1-RNP double-positive patients showed a speckled (AC-4,5) nuclear pattern. Anti-RuvBL1/2 patients predominantly showed speckled nuclear (5/6) and/or cytoplasmic staining (5/6). In anti-Ku patients, staining was speckled nuclear (AC-4,5) in all cases (7/7), with additional nucleolar staining in two cases. Concomitant anti-TRIM21/Ro52 was frequent in anti-SMN and anti-RuvBL1/2 (12/15, 80%) but absent in anti-Ku (0/7) sera.

### 3.3. Muscle-predominant scleromyositis escapes conventional SSc classification criteria

The distribution of individual SSc features, grouped into ACR/EULAR, non-ACR/EULAR and myologic categories, is detailed in Supplementary Table 1. The three recently proposed exploratory entry points for scleromyositis [2] were applied hierarchically to the cumulative data. Entry 1 (established ACR/EULAR SSc) captured 11 patients, Entry 2 (Raynaud phenomenon or digital ischemic damage, ANA ≥ 1/640, with additional SSc features) captured four more, and Entry 3 (myopathy with ≥3 SSc features) captured another six. Only one anti-RuvBL1/2 patient remained uncaptured (see description below, and Supplementary Table 2).

Seven of 22 patients (32%) had neither Raynaud phenomenon nor digital ulcers during follow-up. All seven had muscle weakness, and 5/6 with available nailfold videocapillaroscopy had normal findings. Two additional patients further illustrated muscle-predominant presentations with few or no extramuscular SSc manifestations at biopsy. An anti-Ku patient had elevated CK (1,200 IU/L) and IMNM-like pathology with prominent BM reduplication, and developed Raynaud phenomenon 13 years later, followed by interstitial lung disease, despite persistently normal nailfold capillaroscopy. An anti-RuvBL1/2 patient with isolated cytoplasmic staining had elevated CK (2,762 IU/L), head drop, diaphragmatic weakness, and IMNM-like pathology with ≥4 BM layers in 45% of capillaries (below the previously published stringent threshold of 50% [8]), without developing additional SSc manifestations during approximately 10 years of follow-up.

### 3.4. Myofiber and inflammatory pathology in scleromyositis subgroups compared with IMNM

Muscle biopsies from all three scleromyositis groups frequently showed an IMNM-like pattern, with scattered necrotic and regenerating fibers and little or no lymphocytic infiltration, and similar necrosis/regeneration scores compared to anti-HMGCR controls (*p* = ns) (Fig. 1, Table 2). Other patterns included MMCP, particularly conspicuous in anti-RuvBL1/2, which also had the lowest VAS on HES, with a significant difference among the three scleromyositis groups (*p = 0.04*). Perifascicular atrophy was observed only in anti-SMN (2/9, *p* = ns for both comparisons). Endomysial fibrosis was absent or mild in 20/22 scleromyositis biopsies, including all six anti-RuvBL1/2 cases, which did not differ significantly from anti-HMGCR IMNM (*p* = ns).

**Fig. 1.**
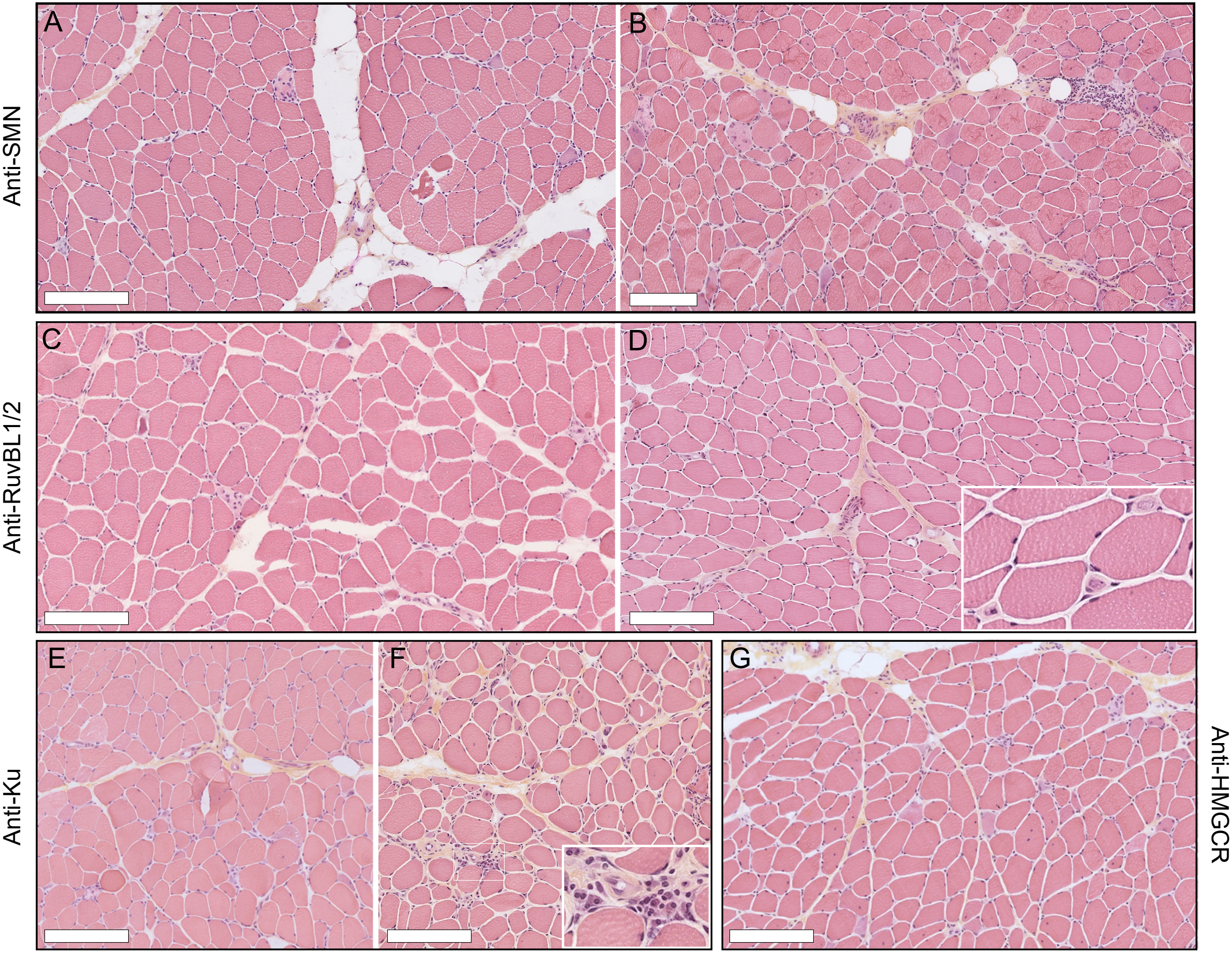
Common light microscopic patterns of anti-SMN, anti-RuvBL1/2 and anti-Ku scleromyositis compared with immune-mediated necrotizing myopathy (IMNM). (A, B) Anti-SMN scleromyositis with an IMNM-like pattern with minimal inflammation (A) or with focal perimysial infiltrates (B). (C, D) Anti-RuvBL1/2 scleromyositis with an IMNM-like pattern (C) or minimal myositis with capillary pathology (MMCP) pattern (D) characterized by conspicuous endomysial capillary profiles (inset), without significant myofiber necrosis or inflammation. (E, F) Anti-Ku scleromyositis with an IMNM-like pattern (E) or a fibrotic, mildly inflammatory pattern with frequent perimysial plasma cells (inset). (G) Anti-HMGCR IMNM with a typical pattern of scattered necrotic and regenerating fibers with minimal inflammation. Hematoxylin-eosin-saffron. All scale bars, 200 µm.

**Table 2.**
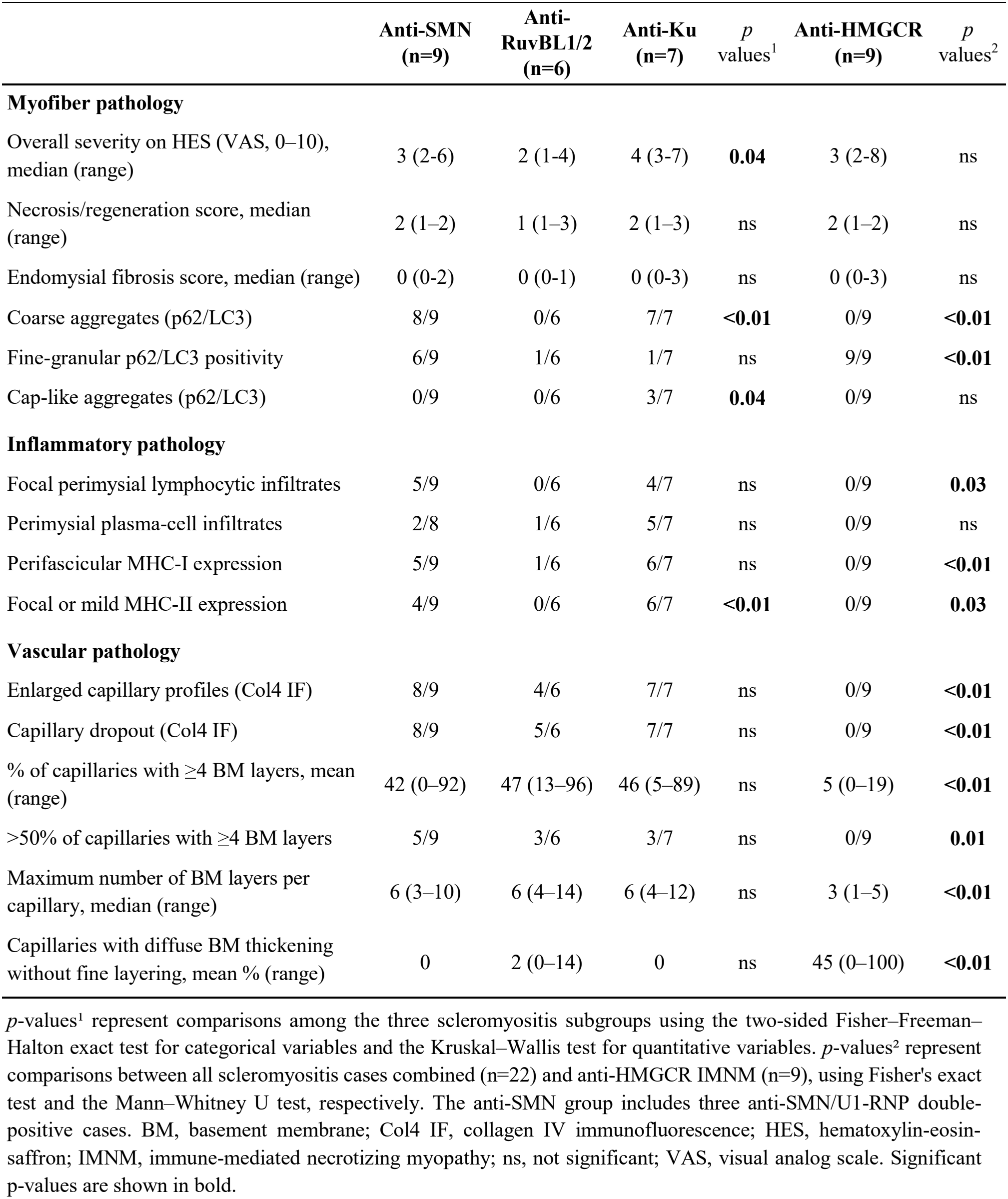
Histopathological features of anti-SMN, anti-RuvBL1/2 and anti-Ku scleromyositis compared with anti-HMGCR IMNM.

|  | **Anti-SMN (n=9)** | **Anti-RuvBL1/2 (n=6)** | **Anti-Ku (n=7)** | *p* values<sup>1</sup> | **Anti-HMGCR (n=9)** | *p* values<sup>2</sup> |
|---|---|---|---|---|---|---|
| **Myofiber pathology** |  |  |  |  |  |  |
| Overall severity on HES (VAS, 0–10), median (range) | 3 (2-6) | 2 (1-4) | 4 (3-7) | **0.04** | 3 (2-8) | ns |
| Necrosis/regeneration score, median (range) | 2 (1–2) | 1 (1–3) | 2 (1–3) | ns | 2 (1–2) | ns |
| Endomysial fibrosis score, median (range) | 0 (0-2) | 0 (0-1) | 0 (0-3) | ns | 0 (0-3) | ns |
| Coarse aggregates (p62/LC3) | 8/9 | 0/6 | 7/7 | **<0.01** | 0/9 | **<0.01** |
| Fine-granular p62/LC3 positivity | 6/9 | 1/6 | 1/7 | ns | 9/9 | **<0.01** |
| Cap-like aggregates (p62/LC3) | 0/9 | 0/6 | 3/7 | **0.04** | 0/9 | ns |
| **Inflammatory pathology** |  |  |  |  |  |  |
| Focal perimysial lymphocytic infiltrates | 5/9 | 0/6 | 4/7 | ns | 0/9 | **0.03** |
| Perimysial plasma-cell infiltrates | 2/8 | 1/6 | 5/7 | ns | 0/9 | ns |
| Perifascicular MHC-I expression | 5/9 | 1/6 | 6/7 | ns | 0/9 | **<0.01** |
| Focal or mild MHC-II expression | 4/9 | 0/6 | 6/7 | **<0.01** | 0/9 | **0.03** |
| **Vascular pathology** |  |  |  |  |  |  |
| Enlarged capillary profiles (Col4 IF) | 8/9 | 4/6 | 7/7 | ns | 0/9 | **<0.01** |
| Capillary dropout (Col4 IF) | 8/9 | 5/6 | 7/7 | ns | 0/9 | **<0.01** |
| % of capillaries with ≥4 BM layers, mean (range) | 42 (0–92) | 47 (13–96) | 46 (5–89) | ns | 5 (0–19) | **<0.01** |
| >50% of capillaries with ≥4 BM layers | 5/9 | 3/6 | 3/7 | ns | 0/9 | **0.01** |
| Maximum number of BM layers per capillary, median (range) | 6 (3–10) | 6 (4–14) | 6 (4–12) | ns | 3 (1–5) | **<0.01** |
| Capillaries with diffuse BM thickening without fine layering, mean % (range) | 0 | 2 (0–14) | 0 | ns | 45 (0–100) | **<0.01** |

*p*-values<sup>1</sup> represent comparisons among the three scleromyositis subgroups using the two-sided Fisher–Freeman–Halton exact test for categorical variables and the Kruskal–Wallis test for quantitative variables. *p*-values<sup>2</sup> represent comparisons between all scleromyositis cases combined (n=22) and anti-HMGCR IMNM (n=9), using Fisher's exact test and the Mann–Whitney U test, respectively. The anti-SMN group includes three anti-SMN/U1-RNP double-positive cases. BM, basement membrane; Col4 IF, collagen IV immunofluorescence; HES, hematoxylin-eosin-saffron; IMNM, immune-mediated necrotizing myopathy; ns, not significant; VAS, visual analog scale. Significant p-values are shown in bold.

When present, perimysial lymphocytic infiltrates were generally focal and were observed in anti-SMN (5/9) and anti-Ku (4/7), but not in anti-RuvBL1/2 (0/6) (9/16 vs 0/6, *p* < 0.05). One case of anti-Ku showed extensive fasciitis with lymphoid structures and abundant plasma cells. Perimysial plasma-cell infiltrates were particularly conspicuous and frequent in anti-Ku (5/7), compared to anti-SMN (2/8) and anti-RuvBL1/2 (1/6), although the difference was not statistically significant.

Perifascicular MHC-I expression was more frequent in scleromyositis than anti-HMGCR (12/22 vs 0/9, *p* < 0.01), as was MHC-II expression (10/22 vs 0/9, *p* = 0.03). Among the three scleromyositis groups, perifascicular MHC-I expression was least frequent in anti-RuvBL1/2 (1/6), compared to anti-SMN (5/9) and anti-Ku (6/7), although the difference was not significant. Focal or mild MHC-II expression was seen in anti-SMN (4/9) and anti-Ku (6/7) but was absent in anti-RuvBL1/2 patients (0/6) (*p* < 0.01). No sarcoplasmic MxA expression was detected in any of the 31 biopsies. Sarcolemmal C5b-9 deposits were generally inconspicuous and seen at similar frequency in scleromyositis and anti-HMGCR (15/22 vs 6/9, *p* = ns).

### 3.5. Capillary pathology is similar across the three scleromyositis groups and distinct from IMNM

On collagen IV immunofluorescence, enlarged capillary profiles were seen in 19/22 scleromyositis cases and none of the anti-HMGCR controls (*p* < 0.01), frequently accompanied by capillary dropout (20/22 vs 0/9, *p* < 0.01) (Fig. 2). On electron microscopy, scleromyositis capillaries showed prominent reduplication of the BM layers, increased numbers of ensheathed pericyte processes, and endothelial changes ranging from activation to marked atrophy, often with luminal narrowing or collapse. The mean proportion of capillaries with ≥4 BM layers was 44% in scleromyositis compared to 5% in anti-HMGCR (*p* < 0.01). Using our previously established definition of prominent BM reduplication (≥4 layers in >50% of capillaries), 11/22 scleromyositis cases met this threshold compared to none of the anti-HMGCR controls (*p* = 0.01). The median maximum number of BM layers per capillary was 6 vs 3, respectively (*p* < 0.01). No significant differences were found between the three scleromyositis groups for these ultrastructural parameters (*p* = ns for all). Diffuse BM thickening without fine layering was much more frequent in anti-HMGCR, affecting a mean of 45% of capillaries compared to 1% in scleromyositis (*p* < 0.01). None of the cases showed endothelial tubuloreticular inclusions.

**Fig. 2.**
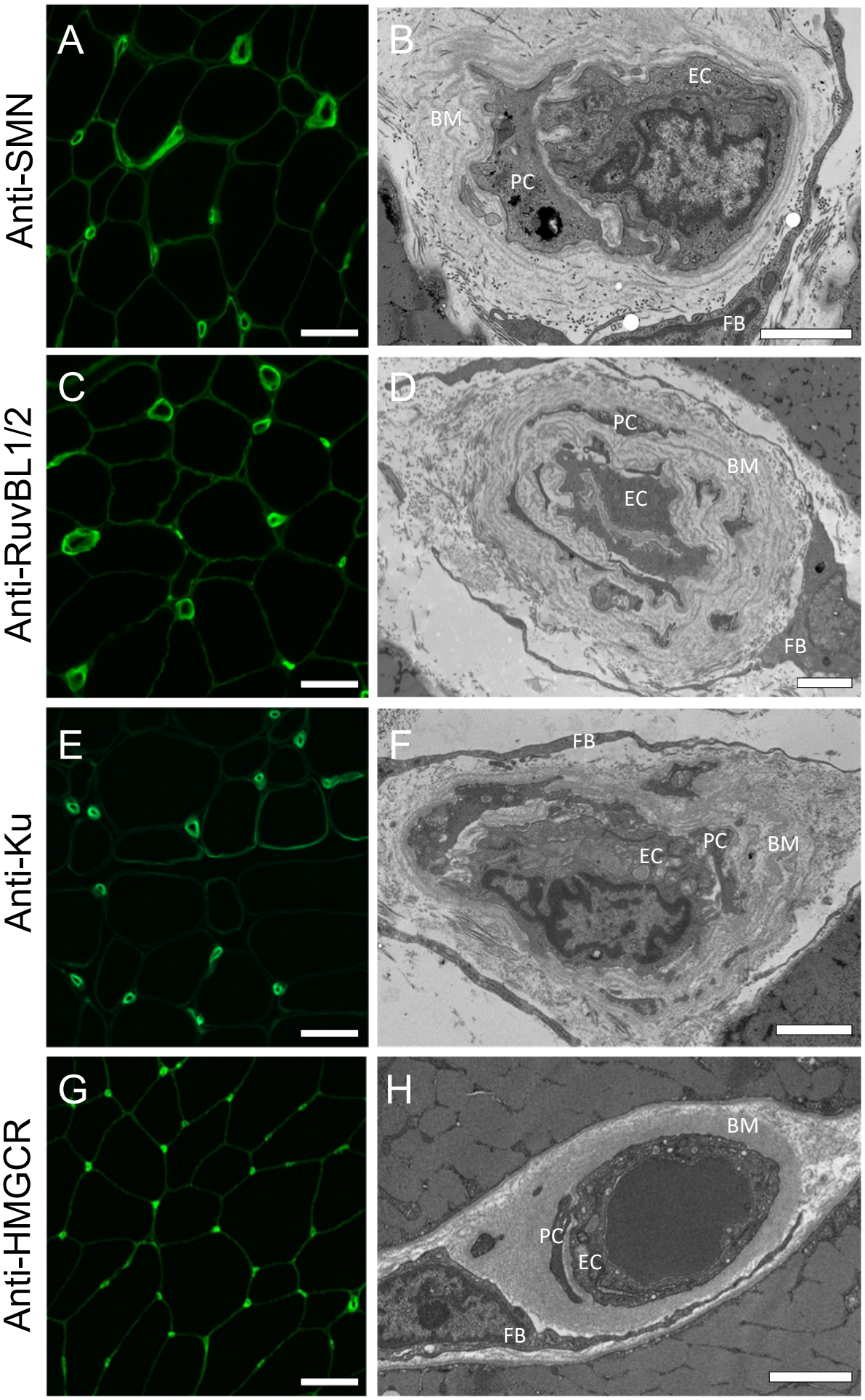
Capillary pathology in anti-SMN, anti-RuvBL1/2 and anti-Ku scleromyositis compared with immune-mediated necrotizing myopathy (IMNM). Left, representative fields of collagen IV immunofluorescence; right, electron microscopy. (A, B) Anti-SMN scleromyositis. (A) Variably enlarged capillary profiles and capillary dropout. (B) Collapsed capillary with a slit-like lumen, endothelial atrophy, prominent reduplication of fine BM layers and ensheathed pericyte processes. (C, D) Anti-RuvBL1/2 scleromyositis. (C) Markedly enlarged capillary profiles and capillary dropout. (D) Prominent BM reduplication with ensheathed pericyte processes and marked endothelial atrophy. (E, F) Anti-Ku scleromyositis. (E) Enlarged capillary profiles and capillary dropout. (F) Collapsed capillary with a slit-like lumen, irregular and attenuated endothelium, BM reduplication and ensheathed pericyte processes. (G, H) Anti-HMGCR IMNM with diabetes. (G) Capillary profiles without conspicuous enlargement or dropout. (H) Patent capillary with diffuse BM thickening without fine layering. EC, endothelial cell; PC, pericyte; FB, fibroblast; BM, basement membrane. Scale bars: 50 µm (A, C, E, G) and 2 µm (B, D, F, H).

### 3.6. Anti-SMN and anti-Ku share distinctive autophagy-associated myofiber pathology

Immunohistochemistry for p62 and LC3 revealed centrally located (Fig. 3A and E) or subsarcolemmal (Fig. 3B and F) coarse granular aggregates in 8/9 anti-SMN and 7/7 anti-Ku cases, but none of the anti-RuvBL1/2 cases or anti-HMGCR controls (*p* < 0.01, Table 2). Their absence in anti-RuvBL1/2 biopsies was notable despite elevated CK levels and histological evidence of myofiber necrosis/regeneration in every case. Cap-like aggregates (Fig. 3G) were restricted to anti-Ku biopsies (3/7, *p* = 0.04 among scleromyositis groups). Conversely, fibers with fine-granular IMNM-like sarcoplasmic p62 positivity were present in all anti-HMGCR cases and in 6/9 anti-SMN, but only 1/6 anti-RuvBL1/2 and 1/7 anti-Ku (*p* < 0.01 for scleromyositis vs IMNM) (Fig. 3C, D and H). In scleromyositis, however, these fibers were only seen in small numbers. Coarse aggregates often showed equally conspicuous or stronger LC3 than p62 staining, whereas fine-granular staining was usually more prominent with p62. Some coarse aggregates showed morphological resemblance to those described in inclusion body myositis, although none of the biopsies showed an overall histopathological pattern suggestive of that diagnosis. AcP activity was absent in most p62/LC3-positive fibers, including all cap-like aggregates, with only occasional faint staining in coarse aggregates.

**Fig. 3.**
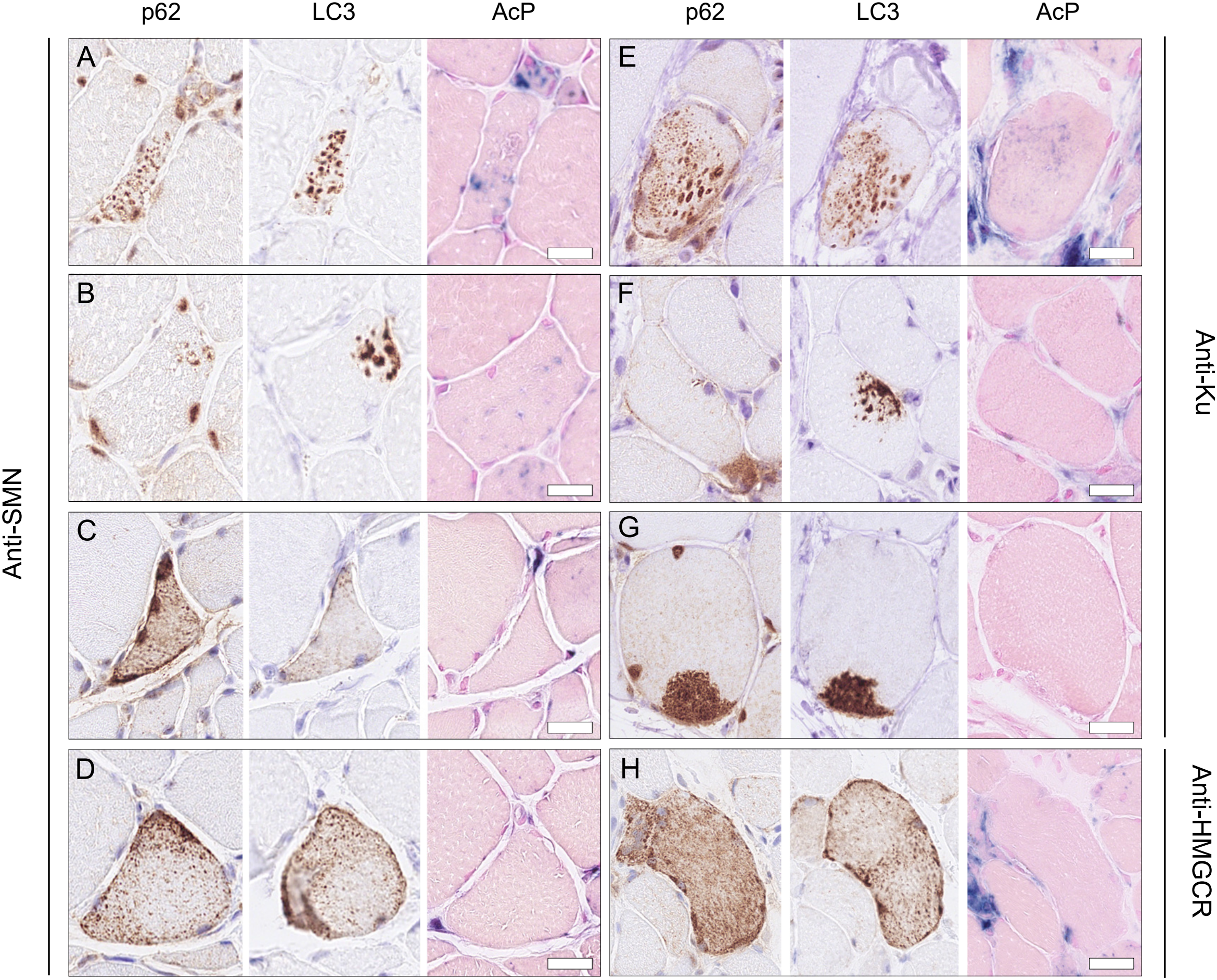
Patterns of p62, LC3 and acid phosphatase (AcP) staining in anti-SMN and anti-Ku scleromyositis compared with immune-mediated necrotizing myopathy (IMNM). Corresponding sections stained for p62, LC3 and AcP (left to right). (A–D) Anti-SMN scleromyositis. (A) Centrally located coarse granular aggregates with prominent p62 and LC3 positivity and faint AcP activity. (B) Coarse subsarcolemmal aggregates with markedly stronger LC3 than p62 staining and absent AcP activity. (C) Fine-granular sarcoplasmic p62 staining with prominent nuclear positivity, much weaker LC3 staining and absent AcP activity. (D) Fine-granular IMNM-like sarcoplasmic p62 staining with less conspicuous LC3 positivity and absent AcP activity. (E–G) Anti-Ku scleromyositis. (E) Centrally located coarse granular aggregates with prominent p62 and LC3 positivity and faint AcP activity, resembling those in A. (F) Coarse subsarcolemmal aggregates with markedly stronger LC3 than p62 staining and absent AcP activity, resembling those in B. (G) Cap-like aggregates strongly positive for both p62 and LC3, without corresponding AcP activity. (H) Anti-HMGCR IMNM. Fine-granular sarcoplasmic and subsarcolemmal p62 positivity with less conspicuous LC3 staining and absent AcP activity. All scale bars, 20 µm.

Modified Gomori trichrome revealed focal, nonspecific rimmed vacuoles in 2/9 anti-SMN, 3/7 anti-Ku and 1/9 anti-HMGCR cases, but none of the anti-RuvBL1/2 cases (*p* = ns for both comparisons); focal myofibrillar disorganization was observed in 3/9 anti-SMN, 2/6 anti-RuvBL1/2, 2/7 anti-Ku and 1/9 anti-HMGCR cases (*p* = ns for both comparisons) (Supplementary Fig. 1). Both findings were invariably limited to a small number of fibers and, when present, were less conspicuous than p62/LC3-positive aggregates. NADH-TR did not reveal additional myofibrillar abnormalities, and COX-SDH did not reveal mitochondrial accumulation or an increased frequency of COX-deficient fibers beyond that expected for age in any of the four groups.

On electron microscopy, anti-SMN and anti-Ku biopsies showed complex autophagic vacuoles and multilamellar membranous whorls (myelin figures) containing sarcoplasmic material with varying degrees of degradation (Fig. 4). In one anti-SMN case, thin osmiophilic membranes extended along and partially enclosed relatively preserved myofibrils and appeared continuous with adjacent myelin figures. The enclosed material included recognizable myofilaments, partially degraded fibrillogranular material and mitochondria (Fig. 4A–C). Other anti-SMN cases showed extensive myofibrillar disorganization and complex autophagic vacuoles containing glycogen-rich sarcoplasm and partially degraded organelles (Fig. 4D–F). In anti-Ku, autophagic vacuoles were concentrated within areas of myofibrillar disorganization and contained fibrillogranular material resembling adjacent disrupted myofibrillar components (Fig. 4G–I).

**Fig. 4.**
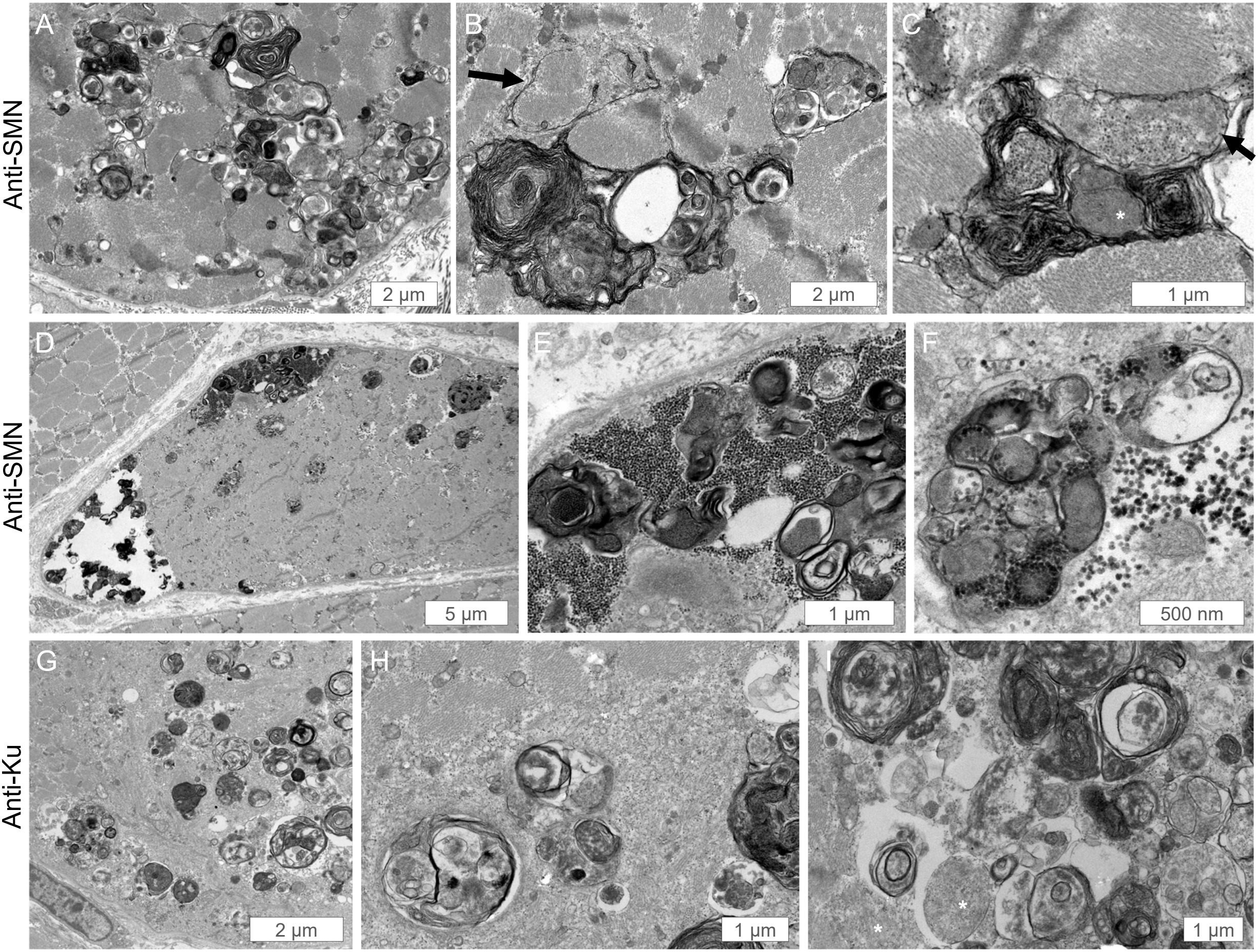
Ultrastructural features of autophagic vacuolar pathology in anti-SMN and anti-Ku scleromyositis. (A–C) Anti-SMN scleromyositis. (A) Intermyofibrillar accumulation of complex autophagic vacuoles and osmiophilic multilamellar whorls (myelin figures), surrounded by relatively preserved myofibrils. (B) Thin osmiophilic membranes extending along and partially enclosing relatively intact myofibrils (arrow), with apparent continuity with adjacent myelin figures and compartments containing partially degraded sarcoplasmic material. (C) Higher magnification showing partially degraded fibrillogranular material alongside relatively preserved myofilaments (arrow), retaining the orientation of adjacent non-enclosed myofilaments. The asterisk indicates a recognizable mitochondrion within a membrane-bound compartment. (D–F) Anti-SMN scleromyositis. (D) Diffuse myofibrillar disorganization with large subsarcolemmal autophagic vacuoles containing numerous myelin figures. (E, F) Higher magnifications of vacuoles containing free and membrane-bound glycogen, together with multilamellar compartments enclosing partially degraded sarcoplasmic material. (G–I) Anti-Ku scleromyositis. (G, H) Clusters of autophagic vacuoles restricted to areas of myofibrillar disorganization and containing variably degraded sarcoplasmic material. (I) Membrane-enclosed fibrillogranular material resembling adjacent non-enclosed material (asterisks), suggesting sequestration of disorganized myofibrillar components.

### 3.7. Histopathological findings in anti-SMN and anti-SMN/U1-RNP double-positive cases

Among the nine anti-SMN cases, three were also positive for anti-U1-RNP. The frequencies of coarse p62/LC3 aggregates (6/6 vs 2/3), enlarged capillary profiles (6/6 vs 2/3), and prominent BM reduplication (4/6 vs 1/3) did not differ significantly between the two subsets (all *p* = ns). Exclusion of the three double-positive cases did not alter the significant differences between scleromyositis and anti-HMGCR IMNM in coarse aggregates, enlarged capillary profiles, or prominent BM reduplication (all *p* < 0.05).

## 4. Discussion

Herein, we provide the first systematic histopathological and ultrastructural characterization of anti-SMN scleromyositis, in comparison with anti-RuvBL1/2 and anti-Ku scleromyositis and anti-HMGCR IMNM controls. Despite sharing characteristic microangiopathy, the three scleromyositis subsets showed important differences in inflammatory and autophagy-associated myofiber pathology.

The distinction between scleromyositis and IMNM has become increasingly relevant as the serological spectrum of necrotizing myopathies has expanded. In 2019, Lim et al. [15] reported a higher prevalence of associated connective tissue diseases (22% vs 9%) and extramuscular manifestations (50% vs 16%) in seronegative IMNM compared with anti-SRP and anti-HMGCR positive IMNM. These observations suggested that some patients presenting with apparently “seronegative” IMNM (i.e., without anti-SRP or anti-HMGCR) might instead have muscle involvement from a *forme fruste* connective tissue disease. Indeed, myofiber necrosis is a pattern of injury shared by several myositis subsets rather than a feature specific to anti-SRP or anti-HMGCR IMNM.

Scleromyositis has also remained underrecognized clinically. As recently emphasized [2], patients may present with predominant muscle involvement and subtle SSc features, often without skin thickening (*sine scleroderma*), and fail to fulfill conventional SSc classification criteria [5]. Muscle biopsy can be particularly informative in this setting. Siegert et al. [7] described the MMCP pattern, while our previous study demonstrated that marked capillary BM reduplication represents a characteristic feature of scleromyositis across otherwise heterogeneous histopathological patterns [8]. These findings underscore the value of careful assessment of endomysial capillaries by light microscopy and, whenever feasible, electron microscopy, particularly in patients presenting with an apparently seronegative IMNM-like pattern.

The available literature supports a broad spectrum of overlapping pathological patterns in scleromyositis, with partly distinct serological associations. Paik et al. [20] described a predominantly fibrosing myopathy associated with anti-topoisomerase I and anti-U3RNP antibodies. In anti-PM/Scl-positive patients with sclerodermatomyositis, Pinal-Fernandez et al. [21] reported frequent primary inflammation, defined by lymphocytes surrounding and invading non-necrotic myofibers. And in a series of patients with brachio-cervical inflammatory myopathy, which included anti-PM/Scl-positive patients and patients with SSc overlap, Kleefeld et al. [22] documented dense endomysial T-cell inflammation and B-cell/plasma-cell-rich clusters. IMNM-like and MMCP patterns have also been described across several serological backgrounds, including anti-U1-RNP, anti-centromere, anti-Ku, anti-topoisomerase I and anti-RNA polymerase III [7,23,24]. Our findings extend this spectrum to anti-SMN and anti-RuvBL1/2 scleromyositis, with necrotizing and/or MMCP patterns accompanied by distinct inflammatory and intracellular abnormalities. Together, these observations suggest that fibrosis, lymphocytic inflammation, myofiber necrosis and capillary pathology represent variably combined components of scleromyositis, rather than mutually exclusive histological subsets. Such overlap also challenges a predominantly myofiber-centered approach to classifying seronegative IMNM, highlighting the potential value of a capillary-centered approach.

Detailed examination of the different compartments of the muscle microenvironment has helped identify antibody-associated patterns of injury in autoimmune myositis. Studies by Nishino and colleagues demonstrated that myofiber pathology, inflammatory infiltrates, MHC expression and microvascular abnormalities vary according to autoantibody specificity in dermatomyositis and antisynthetase syndrome [25,26]. More recently, Holzer et al. [9] extended this approach to intracellular protein aggregation and autophagy-associated pathology, characterizing anti-Ku myositis as an acquired inflammatory protein-aggregate myopathy. Our findings further extend these seropathological observations to anti-SMN and anti-RuvBL1/2 scleromyositis. Anti-SMN shared the frequent coarse p62/LC3-positive aggregates observed in anti-Ku, whereas these were absent in anti-RuvBL1/2 despite comparable necrosis/regeneration scores and prominent capillary abnormalities. Anti-RuvBL1/2 also showed relatively mild abnormalities on routine HES, consistent with the frequent MMCP pattern, and lacked lymphocytic infiltrates and MHC-II expression. Thus, scleromyositis appears to encompass distinct inflammatory and intracellular stress responses superimposed on a shared microvascular pathology.

These associations are particularly interesting in light of recent evidence supporting a direct pathogenic role for autoantibodies targeting intracellular proteins. Pinal-Fernandez et al. [27] demonstrated that several myositis autoantibodies, including anti-Mi2, anti-PM/Scl, anti-MDA5 and anti-HMGCR, can enter myofibers and localize within the same subcellular compartments as their target antigens. More recently, transcriptomic changes in anti-PM/Scl myositis provided functional evidence of interference with the nuclear RNA exosome complex [28], and intracellular antibody localization has also been demonstrated in anti-Ku myositis [28,29]. Complementing these findings, Giannini et al. [29] demonstrated that anti-HMGCR antibodies can directly inhibit HMGCR. Although direct functional effects of anti-SMN, anti-RuvBL1/2, anti-Ku or anti-TRIM21/Ro52 antibodies remain to be established, the distinct pathological patterns observed here are consistent with antibody-associated differences in myofiber and endothelial injury. The relative dissociation between capillary and myofiber pathology in anti-RuvBL1/2, together with transcriptomic evidence of cellular stress in myofibers, endothelial cells and fibro-adipogenic progenitors (FAPs) in anti-PM/Scl myositis [28], raises the possibility that different scleromyositis-associated autoantibodies may preferentially affect different cell types.

Although predominantly fibrosing myopathy was recently reported in 33 of 71 patients with SSc-associated myopathy by Le Gouellec et al. [30] and 14 of 52 by Matas-García et al. [31], endomysial fibrosis was absent or mild in 20 of 22 biopsies in our cohort, including all six anti-RuvBL1/2 cases. Both light and electron microscopy revealed conspicuous capillary abnormalities, including capillary dropout, BM reduplication, endothelial activation and luminal narrowing. These findings suggest that microvascular pathology may become established before appreciable tissue fibrosis. This possibility is consistent with emerging evidence of early vascular involvement in SSc. Wu et al. [32] identified immune activation and circulating markers of vascular injury in asymptomatic SSc-autoantibody-positive individuals, while Xiao et al. [33] demonstrated vascular disruption and endothelial-to-mesenchymal transition in an experimental model using human blood vessel organoids exposed to SSc serum.

The discordance between muscular and digital microvascular involvement was also apparent clinically. Several patients exhibited muscle weakness and capillary pathology despite the absence of Raynaud phenomenon or digital ulcers, with normal nailfold videocapillaroscopy in most of those examined. In one anti-Ku patient, muscle microangiopathy was documented 13 years before the onset of Raynaud phenomenon, while an anti-RuvBL1/2 patient retained an isolated muscular phenotype during a 10-year follow-up. These observations raise the possibility of a muscle-first vasculopathy in some patients with scleromyositis, in which microvascular injury may be detectable in skeletal muscle before, or even without, digital vasculopathy. Whether these findings reflect different stages of disease evolution or persistent organ-specific vascular phenotypes remains uncertain. While VEDOSS has improved recognition of very early SSc, its focus on patients presenting with Raynaud phenomenon may overlook those in whom the earliest evidence of microangiopathy is found in skeletal muscle rather than in the skin vasculature [34].

The autophagy-associated abnormalities in anti-SMN and anti-Ku were particularly intriguing. Both showed conspicuous coarse p62/LC3-positive aggregates, distinct from the predominantly fine-granular p62 staining of anti-HMGCR IMNM, while anti-Ku also exhibited the cap-like aggregates described by Holzer et al. [9]. Remarkably, these abnormalities were much more extensive than the nonspecific focal rimmed vacuoles and myofibrillar disorganization identifiable on Gomori trichrome. Electron microscopy revealed complex autophagic vacuoles containing membranous whorls and partially degraded sarcoplasmic material, often closely associated with myofibrils. In anti-SMN, thin osmiophilic membranes were occasionally seen partially enclosing relatively preserved myofibrils, suggesting their progressive sequestration into autophagic compartments. In anti-Ku, similar vacuoles were more often clustered within areas of myofibrillar disruption. Whether these vacuoles contribute directly to myofibrillar injury by engulfing otherwise normal myofibrils or represent a secondary response aimed at clearing already damaged myofibrils remains uncertain.

Of particular interest, AcP activity was absent in cap-like aggregates and only occasionally weak in coarse aggregates. Given that AcP is a lysosomal hydrolase, these findings challenge the assumption that autophagic vacuoles containing myelin figures necessarily represent mature autolysosomes. Some may instead represent autophagosomes or incompletely matured degradative compartments. Whether the accumulation of autophagic material results from an increased burden of abnormal proteins, impaired clearance, or both remains unclear. Interestingly, SMN itself undergoes p62-dependent autophagic degradation [36], raising the possibility that anti-SMN antibodies interfere with this process and promote SMN accumulation within autophagic vacuoles. This hypothesis warrants further investigation.

These distinctive histopathological findings may have important diagnostic implications. In patients presenting *sine scleroderma* with an IMNM-like biopsy, capillary abnormalities or autophagy-associated staining patterns may provide the key clues prompting specialized testing for anti-SMN or anti-RuvBL1/2. Although their relative prevalence remains uncertain, Shen et al. [37] identified anti-SMN, anti-RuvBL1/2 and anti-Ku in similar proportions in a cohort of 250 myositis patients [38], suggesting that anti-SMN and anti-RuvBL1/2 may each be as prevalent as anti-Ku. Moreover, a positive anti-Ku result on a commercial line-blot panel should not preclude specialized SSc serological testing [39] when the integrated clinico-sero-pathological findings are discordant [40], particularly given the high rate of false-positive anti-Ku results reported with such assays [41,42].

Two contrasting seropathological profiles may help recognize these patients (Table 3). Anti-SMN scleromyositis combines prominent capillary pathology with coarse p62/LC3-positive aggregates and a nuclear-dot ANA pattern (AC-6,7), whereas anti-RuvBL1/2 is characterized by marked capillary abnormalities despite otherwise minimal histopathological changes, absent coarse aggregates and MHC-II expression, and a speckled ANA pattern (AC-4,5).

**Table 3.** Clinico-sero-pathological clues prompting specialized testing for anti-SMN complex or anti-RuvBL1/2 antibodies.

| **Anti-SMN complex** | **Anti-RuvBL1/2** |
|---|---|
| Few/multiple nuclear dots (AC-6,7)* ANA pattern with or without cytoplasmic staining | Speckled (AC-4,5)<br>and/or cytoplasmic (AC-19,20)** ANA pattern |
| Frequent concurrent anti-TRIM21/Ro52 | Frequent concurrent anti-TRIM21/Ro52 |
| Sine or limited scleroderma | Sine, limited or diffuse scleroderma |
| ILD | ILD |
| Myocarditis | Myocarditis |
| Necrotizing | Necrotizing or MMCP |
| Focal perimysial lymphocytic infiltrates | Paucicellular |
| Perifascicular MHC-I +/- MHC-II expression | Rare/absent MHC-I/MHC-II expression |
| Prominent capillary pathology | Prominent capillary pathology |
| Coarse p62/LC3 aggregates | No coarse p62/LC3 aggregates |

\*In cases of double-positivity, the AC-6,7 ANA pattern of anti-SMN may be obscured by the high-titer AC-4,5 pattern of anti-U1-RNP. \*\*Antisynthetase autoantibodies should always be ruled out when a cytoplasmic AC-19,20 ANA pattern is present, as antisynthetase syndrome shares overlapping features with scleromyositis. ANA, antinuclear antibodies; ILD, interstitial lung disease; MMCP, minimal myositis with capillary pathology.

The frequent coexistence of anti-SMN and anti-U1-RNP raises the question of whether anti-SMN defines a distinct muscle phenotype or modifies anti-U1-RNP phenotypic expression. In MCTD, anti-SMN has been associated with more severe SSc manifestations [13], with additional cardiopulmonary associations reported by Todoroki et al. [43]. Amlani et al. [14] previously reported severe necrotizing myopathy in a patient double-positive for anti-SMN and anti-U1-RNP. In our series, however, the characteristic microvascular, inflammatory and autophagy-associated abnormalities were also present in patients with anti-SMN, regardless of concomitant anti-U1-RNP antibodies.

The main limitations of this study are its small serological subgroups, retrospective design and nonblinded histopathological assessment. The cross-sectional nature of muscle biopsies limits our ability to establish the temporal sequence of pathological events and precludes direct assessment of lysosomal maturation and autophagic flux [35]. Whether these abnormalities reflect secondary responses to myofiber injury or direct antibody-mediated disturbances of proteostasis remains unresolved.

## 5. Conclusion

In conclusion, anti-SMN, anti-RuvBL1/2 and anti-Ku scleromyositis share a characteristic microangiopathy but exhibit distinct inflammatory and autophagy-associated myofiber abnormalities. The striking differences in intracellular pathology despite comparable microvascular damage suggest that additional, potentially antibody-specific mechanisms contribute to muscle injury in scleromyositis. Recognition of these seropathological patterns may facilitate the diagnosis of otherwise seronegative, IMNM-like presentations and guide further investigations into the mechanisms of myofiber injury.

## Data Availability

All data produced in the present study are available upon reasonable request to the authors

## Contributorship

Conceptualization and design: BE, YT and OLC.

Acquisition of data: BE, YT, BL, BS, ABD, AB, CC, ID, JK, MH, MJF, MS, VL, SL and OLC

Analysis and interpretation: BE, YT, AM, MG, JK, EOF, MH, VL and OLC

Critical revision of the manuscript for important intellectual content: BE, YT, AM, MG, BS, ABD, AB, CC, ID, JK, EKOF, MH, MJF, MS, VL and OLC

## Acknowledgments

We thank Dr Zeineb Mahjoub for providing clinical information, Dr Paul Sciore for his expertise in serology, Lyne Joyal and Hélène Tanguay for their expertise in electron microscopy and histochemistry, and Melanie Banina and Gemma Perez for administrative support.

## Abbreviations

AcP: acid phosphatase
AIM: autoimmune myositis
BM: basement membrane
Col4 IF: collagen
IV: immunofluorescence
HES: hematoxylin-eosin-saffron
HMGCR: 3-hydroxy-3-methylglutaryl-CoA reductase
IMNM: immune-mediated necrotizing myopathy
MCTD: mixed connective tissue disease
MMCP: minimal myositis with capillary pathology
SSc: systemic sclerosis
VAS: visual analog scale
VEDOSS: Very Early Diagnosis of Systemic Sclerosis

