## Supplementary Tables for "Shared Microangiopathy and Distinct Autophagy-Associated Myofiber Pathology in Anti-SMN Complex, Anti-RuvBL1/2 and Anti-Ku Scleromyositis"

**Supplementary Table 1.** Cumulative systemic sclerosis-associated features in anti-SMN, anti-RuvBL1/2 and anti-Ku scleromyositis.

| SSc-associated feature | Anti-SMN (n=9) | Anti-RuvBL1/2 (n=6) | Anti-Ku (n=7) |
| --- | --- | --- | --- |
| **ACR/EULAR SSc features** | | | |
| Raynaud phenomenon | 6 (67%) | 5 (83%) | 4 (57%) |
| Puffy fingers | 4 (44%) | 2 (33%) | 0 (0%) |
| Sclerodactyly | 3 (33%) | 3 (50%) | 2 (29%) |
| Digital tip ulcers | 2 (22%) | 2 (33%) | 0 (0%) |
| Fingertip pitting scars | 0 (0%) | 2 (33%) | 0 (0%) |
| Telangiectasia | 3 (33%) | 2 (33%) | 0 (0%) |
| Interstitial lung disease | 2 (22%) | 3 (50%) | 4 (57%) |
| Abnormal NVC | 5/8 (63%) | 4/5 (80%) | 4 (57%) |
| Anti-centromere, -topoisomerase I or -RNA polymerase III antibodies | 0 (0%) | 0 (0%) | 0 (0%) |
| **Additional non-ACR/EULAR SSc features** | | | |
| Lower oesophageal dysmotility | 5/8 (63%) | 2 (33%) | 3 (43%) |
| SSc-type small-bowel dysmotility | 0 (0%) | 0 (0%) | 0 (0%) |
| Scleroderma renal crisis | 0 (0%) | 1 (17%) | 0 (0%) |
| Salt-and-pepper depigmentation | 0 (0%) | 0 (0%) | 0 (0%) |
| Trigeminal neuropathy | 3 (33%) | 0 (0%) | 0 (0%) |
| SSc-type calcinosis | 0 (0%) | 0 (0%) | 0 (0%) |
| Myocarditis | 1 (11%) | 4 (67%) | 4 (57%) |
| SSc-like NVC pattern | n/a | n/a | n/a |
| Nucleolar ANA | 0 (0%) | 0 (0%) | 2 (29%) |
| SSc-overlap antibodies (anti-U1RNP, -Ku, -PM/Scl) | 3 (33%) | 0 (0%) | 7 (100%) |
| Other non-CTP SSc-associated antibodies‡ | 9 (100%) | 6 (100%) | 0 (0%) |
| **Myologic SSc features - clinical** | | | |
| Dropped head | 2 (22%) | 1 (17%) | 1 (14%) |
| Camptocormia | 0 (0%) | 0 (0%) | 0 (0%) |
| Brachiocephalic weakness | n/a | n/a | n/a |
| **Myologic SSc features - muscle biopsy** | | | |
| Enlarged capillary profiles (collagen IV IF) | 8 (89%) | 5 (83%) | 7 (100%) |
| Prominent capillary BM reduplication on EM§ | 5 (56%) | 3 (50%) | 3 (43%) |

**Notes.** Values are n (%) within each serological subgroup; n/a is shown when a test was explicitly not available. Clinical findings are cumulative longitudinal observations. NVC, nailfold videocapillaroscopy.

‡Study-defining anti-SMN or anti-RuvBL1/2 antibodies are presented as non-CTP SSc-specific antibodies. Anti-Ku and anti-U1RNP are counted as SSc-overlap antibodies.

§Prominent BM reduplication was defined as ≥4 BM layers involving >50% of capillaries examined by EM. Enlarged capillary profiles were scored using collagen IV IF.

**Source.** Features grouped according to Landon-Cardinal O, Giannini M, Gyger G, Ellezam B. Uncovering scleromyositis: no myth, just missed. Curr Opin Rheumatol. 2026;38:470–480 (Fig. 1).

**Supplementary Table 2.** Patient capture by three proposed exploratory scleromyositis entry points.

| Entry point | Anti-SMN (n=9) | Anti-RuvBL1/2 (n=6) | Anti-Ku (n=7) |
| --- | --- | --- | --- |
| Entry 1 (definite) | 5 (56%) | 4 (67%) | 2 (29%) |
| Entry 2 (more specific) | 1 (11%) | 1 (17%) | 2 (29%) |
| Entry 3 (more sensitive) | 3 (33%) | 0 (0%) | 3 (43%) |
| Not captured | 0 (0%) | 1 (17%) | 0 (0%) |

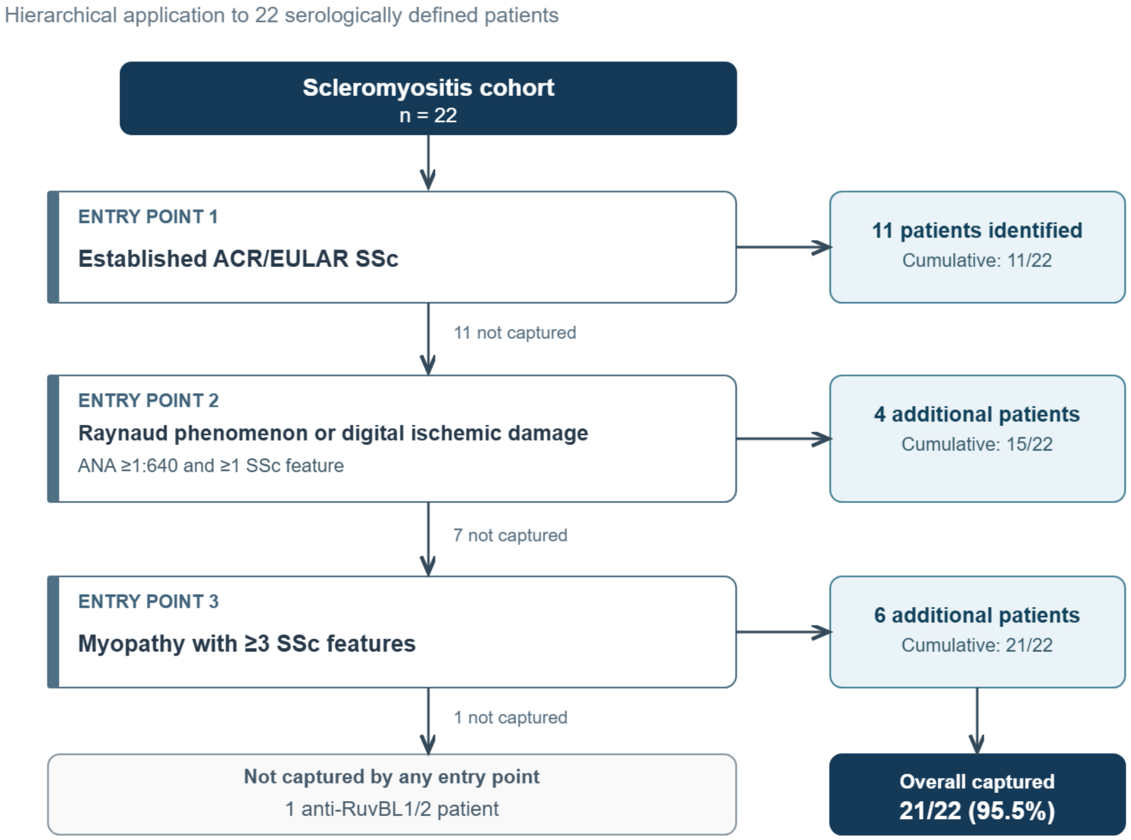


**Notes.** Values are n (%), using the total number of patients in each serological subgroup as denominator. Patients were assigned hierarchically in the order Entry 1 → Entry 2 → Entry 3; each patient is counted only once, at the first qualifying entry point. Percentages may not sum to 100% because of rounding. The analysis uses cumulative clinical information available during follow-up rather than clinical findings at muscle biopsy, and does not establish entry point eligibility at initial presentation.

**Entry 1.** Myopathy and established SSc meeting the 2013 ACR/EULAR classification criteria.

**Entry 2.** Myopathy + Raynaud phenomenon or digital ischemic damage + ANA titer ≥1/640 + ≥1 SSc feature + ≥1 confirmatory feature among: SSc-specific or SSc-overlap autoantibodies, an SSc-active or SSc-like nailfold videocapillaroscopy (NVC) pattern, and/or marked capillary basement membrane reduplication on muscle biopsy.

**Entry 3.** Myopathy + ≥3 SSc features among the ACR/EULAR, non-ACR/EULAR, or myologic SSc features. ACR/EULAR SSc features: Raynaud, puffy fingers, sclerodactyly, digital tip ulcers, fingertip pitting scars, telangiectasia, interstitial lung disease, abnormal NVC, anti-CTP antibodies (CENP-B, topo I, RNAPol3). Non ACR/ELAR SSc features: lower esophageal dysmotility, SSc type small bowel dysmotility, scleroderma renal crisis, salt and pepper depigmentation, trigeminal neuropathy, SSc type calcinosis, myocarditis, SSc-like NVC pattern, nucleolar ANA, SSc-overlap antibodies (U1RNP, Ku, PMScl), CTP-negative SSc-specific antibodies. Myologic SSc features 1) clinical: dropped head, camptocormia, brachiocephalic weakness, 2) muscle biopsy: capillary enlargement on collagen-4 IHC, prominent capillary basement membrane reduplication en electron microscopy.

**Application to this cohort.** For this exploratory assignment, anti-SMN and anti-RuvBL1/2 were treated as SSc-specific autoantibodies alongside SSc-overlap anti-Ku. NVC was recorded only as normal or abnormal, without information on SSc-active or SSc-like pattern specificity. These recently proposed entry points constitute an expert-opinion diagnostic approach and are not validated classification criteria.

**Source of entry-point definitions.** Landon-Cardinal O, Giannini M, Gyger G, Ellezam B. Uncovering scleromyositis: no myth, just missed. Curr Opin Rheumatol. 2026;38:470–480, Fig. 1.
