## Supplementary Figure 1 for "Shared Microangiopathy and Distinct Autophagy-Associated Myofiber Pathology in Anti-SMN Complex, Anti-RuvBL1/2 and Anti-Ku Scleromyositis"

### Slide 1
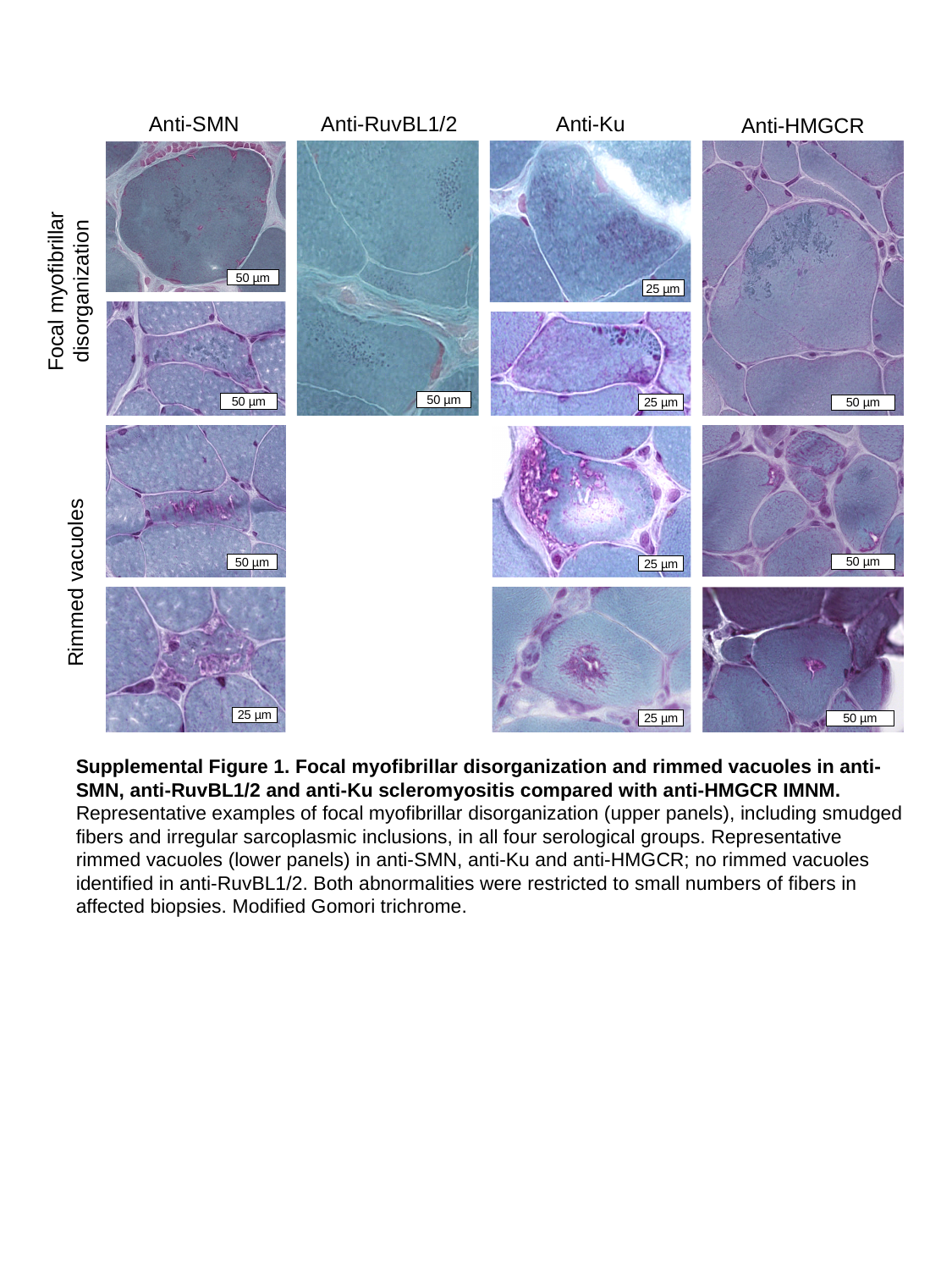

Anti-SMN
Anti-RuvBL1/2
Anti-Ku
Anti-HMGCR
Focal myofibrillar disorganization
50 µm
25 µm
50 µm
50 µm
25 µm
50 µm
50 µm
50 µm
25 µm
Rimmed vacuoles
25 µm
25 µm
50 µm
Supplemental Figure 1. Focal myofibrillar disorganization and rimmed vacuoles in anti-SMN, anti-RuvBL1/2 and anti-Ku scleromyositis compared with anti-HMGCR IMNM. Representative examples of focal myofibrillar disorganization (upper panels), including smudged fibers and irregular sarcoplasmic inclusions, in all four serological groups. Representative rimmed vacuoles (lower panels) in anti-SMN, anti-Ku and anti-HMGCR; no rimmed vacuoles identified in anti-RuvBL1/2. Both abnormalities were restricted to small numbers of fibers in affected biopsies. Modified Gomori trichrome.
